# Identification of a Cerebral Neurophysiological Signature Preceding Vaso-Occlusive Crises in Sickle Cell Disease

**DOI:** 10.64898/2026.12.23.26371396

**Authors:** Pangyu Joo, UnCheol Lee, Andrew Q. Pucka, Steven E. Harte, Ziyue Liu, Richard E. Harris, Ying Wang

## Abstract

**Background:** Vaso-occlusive crises (VOCs) are the unpredictable clinical hallmark of sickle cell disease (SCD). Identifying neurophysiological biomarkers that precede VOCs could shift clinical management from reactive to proactive. This study used longitudinal resting-state electroencephalography (EEG) to determine whether a multivariable neural signature precedes acute VOCs.

**Methods:** We analyzed 132 resting-state EEG sessions from 43 participants with SCD across four periods: distant (>30 days from any VOC), pre-crisis (within 30 days before a VOC), during crisis, and post-crisis (within 30 days after a VOC). Across five frequency bands, we calculated the mean and temporal variability of spatially aggregated band power, median frequency (MF), and weighted phase lag index (wPLI) node degree. These features were evaluated using linear support vector machine (SVM), random forest, and logistic regression classifiers with nested leave-one-subject-out cross-validation and label-permutation testing. Channel-level linear mixed-effects models with cluster-based permutation tests compared each period with the distant period.

**Findings:** Excluding during-crisis sessions left 108 sessions from 35 of the 43 participants for classification, including 20 pre-crisis sessions from 13 participants. For discriminating pre-crisis from distant/post-crisis sessions, areas under the receiver operating characteristic curve were 0.732 (95% CI 0.608–0.840; permutation p = 0.008) for linear SVM, 0.744 (95% CI 0.618–0.857; p = 0.006) for logistic regression, and 0.641 (95% CI 0.508–0.779; p = 0.060) for random forest. Compared with distant sessions, pre-crisis sessions showed clusters of higher delta wPLI over anterior frontal electrodes, higher gamma wPLI over left fronto-central and parieto-occipital electrodes, and greater temporal variability of beta MF over left centro-parietal and bilateral occipital electrodes.

**Interpretation:** These findings suggest that VOCs are preceded by a quantifiable, multivariable electrophysiological signature. This dynamic neural signature is a candidate biomarker of heightened VOC vulnerability, providing a proof-of-concept for non-invasive, EEG-based risk stratification and the future development of preemptive management strategies in SCD.

**Funding:** US National Institutes of Health (5R00AT010012) and Indiana University Health–Indiana University School of Medicine Strategic Research Initiative.

**Research in context:** *Evidence before this study:* Vaso-occlusive crises (VOCs) are the hallmark of sickle cell disease (SCD), but they occur unpredictably, and no validated measure identifies when a VOC event is imminent. Resting-state electroencephalography (EEG) studies in SCD have reported increased theta and delta power, lower alpha frequency, and altered network organization compared with healthy controls. We recently identified elevated explosive synchronization, a marker of brain network hypersensitivity, within 30 days of a VOC and in patients with a higher historical frequency of VOCs in the preceding 12 months. However, these studies were small and cross-sectional and did not examine whether and how brain activity changes with the progression of a VOC event from the aura. Previous studies suggested abnormal vasoconstriction at the periphery measured by finger photoplethysmography during sleep predicted the frequency of VOCs in children with SCD. Wearable physiological signals have also been used to estimate pain during a VOC event, but no longitudinal studies were performed to evaluate the physiobiological alterations across both chronic and acute phases of VOC events within subjects; such alterations can potentially predict the onset of VOC.

*Added value of this study:* In this longitudinal study, resting-state EEG was recorded repeatedly in patients with SCD, and each session was subsequently assigned to a clinical period by its timing relative to VOCs. Machine learning classifiers trained on regional EEG features distinguished sessions recorded in the 30 days before a VOC from distant or post-crisis sessions in participants not used for training. Our results showed that anterior frontal delta and left fronto-parieto-occipital gamma phase synchronization were higher, and the temporal variability of beta median frequency was greater before the onset of a VOC event.

*Implications of all the available evidence:* These new findings, together with our previous evidence of brain network hypersensitivity in SCD, suggest that vulnerability to a VOC is a time-varying brain state that is measurable and trackable with a non-invasive, low-burden recording. The combination of increased synchronization and variability resembles early warning signals of critical transitions, a hypothesis that can be tested with denser peri-VOC recordings and commercially available portable EEG devices. If validated prospectively in larger cohorts, EEG markers could help identify high-risk periods and enable preemptive management of VOC.

## Introduction

Sickle cell disease (SCD) is an autosomal recessive hemoglobinopathy caused by the inheritance of abnormal hemoglobin S (HbS).^1^ Under conditions of deoxygenation, HbS polymerizes, leading to erythrocyte stiffening, increased cellular adhesion, microvascular occlusion, intravascular hemolysis, and chronic inflammation.^2^ The clinical hallmark of SCD is the vaso-occlusive crisis (VOC), characterized by unpredictable episodes of acute, severe ischemic pain that frequently necessitate emergency department visits and hospitalization. A major challenge in the clinical management of SCD is the current lack of objective diagnostic tools to forecast VOCs, which limits therapeutic interventions to largely reactive rather than preemptive approaches.

Historically, the extreme pain experienced during VOCs has been attributed primarily to peripheral nociceptive activation from localized tissue ischemia. However, this peripheral framework does not fully account for the persistent inter-crisis pain, sensory hypersensitivity, and high pain burden that commonly persist in individuals with SCD even in the absence of acute vaso-occlusion. Emerging evidence increasingly supports the role of central sensitization and nociplastic pain mechanisms in SCD, wherein abnormal central pain processing amplifies sensory input.^3,4^ Consistent with this paradigm, structural and functional neuroimaging studies, including electroencephalography (EEG), have revealed widespread cerebral alterations, including disrupted functional connectivity and aberrant slow-wave activity, which are linked to disease severity and pain processing.^5–8^

Dynamical systems theory provides a compelling mathematical framework to comprehend these central alterations by modeling the brain as a complex system operating near critical thresholds, where small perturbations can abruptly alter network synchronization.^9^ Within this context, our prior work proposed that brain networks in SCD are predisposed to explosive synchronization (ES), a first-order (discontinuous) phase transition in which large-scale synchronization emerges suddenly, rather than gradually, once a critical point is crossed.^10^ Because the propensity of a network to undergo ES is associated with heightened sensory responsivity, increased chronic pain scores, and historical VOC frequency, an acute VOC may be linked to the network approaching this critical state transition.^9–11^ The link of increased brain ES to elevated pain sensitivity is supported by our previous studies of ES in fibromyalgia, a prototypical nociplastic pain condition.^12,13^

Although the ES framework offers a mechanistic explanation of brain network instability in SCD, its indices are estimated from the network of all scalp channels and therefore depend on recordings from many channels and on computationally intensive algorithms,^10,12^ which limit its clinical utility for routine longitudinal monitoring. Clinical translation would therefore benefit from neurophysiological markers that can be computed from fewer channels with less computation. Furthermore, the majority of prior EEG investigations in SCD have utilized cross-sectional designs,^7,10,14^ identifying static baseline differences rather than the temporal changes preceding an acute VOC event. A longitudinal approach is thus critical to characterize how spectral power and connectivity metrics differ in the period before a VOC.

In this study, we evaluated longitudinal resting-state EEG data to explore progressive alterations of cerebral biomarkers preceding the onset of VOCs. We hypothesized that the pre-crisis period, defined as the 30 days preceding a VOC, exhibits a distinct neural signature detectable in spectral and connectivity measures. Using a supervised machine learning framework, we tested whether spatially aggregated EEG features, including band power, median frequency, and phase-based functional connectivity, could support the prospective identification of the probability of VOC onset. Specifically, we evaluated the capacity of these neurophysiological features to distinguish the pre-crisis period from distant/post-crisis sessions. Our ultimate goal is to establish a rigorous, objective neurophysiological signature for prospective VOC risk stratification, enabling more proactive and individualized management of SCD.

## Methods

### Study design and participants

This study analyzed the resting-state EEG recordings collected before, during, or after study interventions (Figure 1A) from two interventional clinical studies that were recently completed (ClinicalTrials.gov identifiers: NCT05045820 and NCT06511453). Adolescents and adults with SCD of any genotype who had chronic pain in the past 6 months or a VOC in the past 12 months were eligible; all inclusion and exclusion criteria are listed in Supplementary Table S1. Participant characteristics are summarized in Table 1.

**Figure 1:**
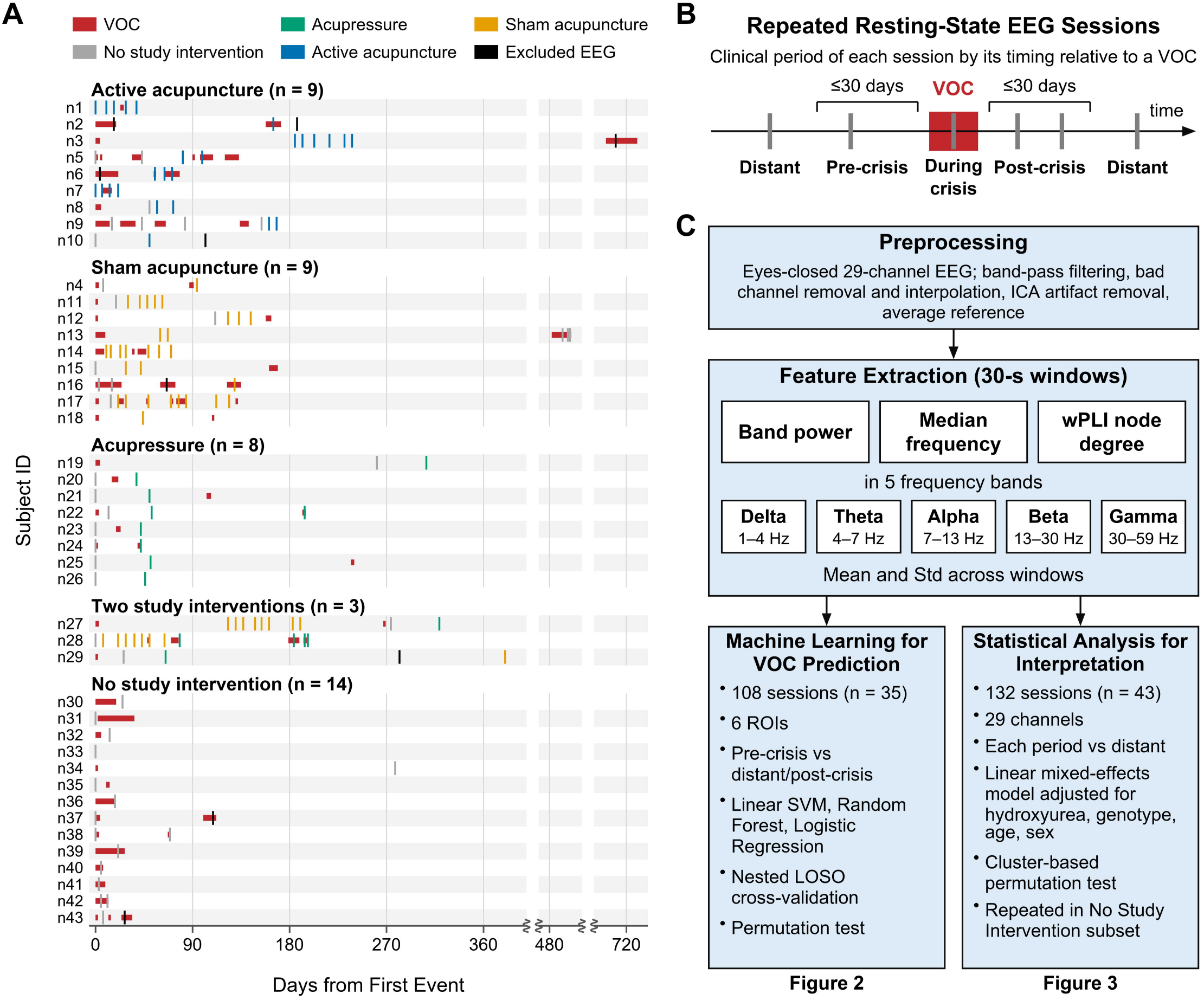
Study design and analytical pipeline. (A) Gantt chart illustrating the longitudinal timeline of resting-state EEG data acquisition for 43 subjects, grouped by study treatment received across analyzed EEG sessions. The x-axis indicates days relative to each subject’s first recorded event (VOC or EEG session); intervals without events are omitted (wavy marks). Colored markers denote specific clinical states and interventions: red blocks represent VOCs; vertical lines indicate No study intervention (gray), Acupressure (green), Active acupuncture (blue), and Sham acupuncture (orange). Black ticks indicate the nine excluded EEG sessions (poor data quality, missing recording files, or data identical to another session). (B) Assignment of the repeated resting-state EEG sessions (vertical lines, as in A) of each participant to clinical periods by their timing relative to a VOC: distant (more than 30 days from any VOC), pre-crisis (within 30 days before a VOC), during crisis, and post-crisis (within 30 days after a VOC). (C) Schematic representation of the computational workflow. Following continuous EEG data acquisition and artifact removal, the signals were processed to extract spectral (Band Power, Median Frequency) and phase-based connectivity (wPLI node degree) features. These physiological features, aggregated into six regions of interest, were subsequently evaluated using a nested cross-validation machine learning framework (Linear SVM, Random Forest, Logistic Regression) for VOC prediction. Finally, post-hoc statistical evaluations utilizing channel-level Linear Mixed-Effects (LME) models and cluster-based permutation tests were conducted to explore the spatial and spectral dynamics across clinical periods, with the channel-level analysis repeated in the No Study Intervention subset.

**Table 1:** Participant characteristics.

|  | **All participants (n = 43)** | **With a pre-crisis session (n = 13)** | **Without a pre-crisis session (n = 22)** | **p** |
|---|---|---|---|---|
| Age, years, median (IQR) | 29 (22–38) | 27 (23–29) | 30 (20–40) | 0.54 |
| Female, n (%) | 26 (60) | 8 (62) | 14 (64) | 1.00 |
| Genotype, n (%) |  |  |  | 0.16 |
| HbSS | 24 (56) | 10 (77) | 9 (41) |  |
| HbSC | 14 (33) | 3 (23) | 8 (36) |  |
| HbSβ<sup>0</sup>-thalassemia | 2 (5) | 0 (0) | 2 (9) |  |
| HbSβ<sup>+</sup>-thalassemia<sup>a</sup> | 3 (7) | 0 (0) | 3 (14) |  |
| Hydroxyurea use, n (%) | 18 (42) | 7 (54) | 6 (27) | 0.16 |
| EEG sessions, median (range) | 2 (1–12) | 4 (1–12) | 2 (1–10) | 0.36 |
| VOCs in study records<sup>b</sup>, median (range) | 1 (0–6) | 2 (1–6) | 1 (0–4) | 0.032 |

The last three columns refer to the 35 participants in the classification analysis; the remaining eight participants contributed only during-crisis sessions. p-values compare participants with and without a pre-crisis session (Mann–Whitney U test for continuous variables; Fisher’s exact test for categorical variables, with genotype grouped as HbSS/HbSβ<sup>0</sup>-thalassemia vs. HbSC/HbSβ<sup>+</sup>-thalassemia). EEG session counts include all four clinical periods. <sup>a</sup>One participant with alpha-thalassemia recorded in the chart was counted as HbSβ<sup>+</sup>-thalassemia. <sup>b</sup>Including VOCs before the first or after the last EEG.

### EEG data acquisition

EEG was recorded in a quiet room using the CGX Quick-32r dry EEG system (CGX Systems, San Diego, CA, USA), which provides 29 fixed scalp EEG channels arranged according to a manufacturer-defined montage based on the 10-20 international standard and an A2 ear channel. Data were acquired wirelessly and recorded using CGX Acquisition. Electrode contact quality was monitored using the headset’s built-in impedance LEDs and the software impedance map with the manufacturer’s recommended impedance threshold of 2,500 kΩ. Reference and ground electrodes were provided via the supplied A1/A2 ear clips. When ear clip placement was not feasible (e.g., due to small earlobes), ECG electrodes were placed over the bilateral mastoid processes in accordance with manufacturer recommendations and served in the same reference/ground configuration.

Resting-state EEG was recorded for 5 minutes with eyes closed. Participants were instructed to remain relaxed, keep their eyes closed, and stay awake. When signs of drowsiness were observed, participants were gently and quietly reminded to remain awake. Participants were seated in a chair with hips flexed to approximately 90° and feet supported on a footrest, or sat upright comfortably in bed when chair seating was not feasible.

### Clinical period definition

To investigate the longitudinal electrophysiological changes associated with VOCs in SCD, the clinical timeline was categorized into four distinct periods (Figure 1B): distant (more than 30 days from any VOC), pre-crisis (within 30 days before a VOC), during crisis, and post-crisis (within 30 days after a VOC). VOCs included both those documented in the medical record and patient-reported VOCs. The 30-day window follows our previous EEG study in SCD^10^ and the conventional definition of the steady state as at least four consecutive weeks after a painful VOC.^15^ Categorizing the continuous timeline into these operational periods provided a structured framework to evaluate whether imminent VOCs could be forecasted using resting-state neurophysiological signals. In cases where a recording session fell within both a post-crisis window (0 to 30 days following a prior VOC) and a pre-crisis window (30 to 0 days preceding a subsequent VOC) due to closely spaced sequential VOCs, the session was assigned to the period of the nearer VOC (n = 12; six pre-crisis and six post-crisis sessions). The timing of sessions relative to VOCs is shown in Supplementary Figure S1.

### EEG preprocessing

Continuous EEG recordings were processed (Figure 1C) in MATLAB utilizing the EEGLAB toolbox.^16^ The raw data were bandpass filtered between 0.5 and 59 Hz to attenuate slow direct-current drifts and 60 Hz power-line noise interference. Each session was analyzed over 240 s of data (118–237 s in five sessions). This standardized the data length across sessions and limited differences in the amount of data entering the spectral and connectivity estimates. Sessions requiring the removal of more than 20 percent of channels were strictly excluded from further analysis to ensure signal fidelity, as were sessions without a recording file and two sessions whose data were identical to those of another session (nine of 141 sessions, leaving 132). Removed channels were interpolated using spherical splines^17^ because features computed from different sets of channels are not directly comparable across sessions. Independent Component Analysis (ICA) was performed using the Infomax algorithm^18^ as implemented in EEGLAB (runica). The ICLabel plugin^19^ was utilized to classify these components; components identified as non-brain artifacts with a probability exceeding 0.95 were removed to minimize subjective bias in artifact rejection. Finally, the signals were re-referenced to the common average.

### Feature extraction and region-of-interest aggregation

After removal of the A2 ear channel, leaving 29 scalp channels, the processed EEG data were segmented into 30-second windows with a 15-second overlap. This window size was selected to obtain stable estimates of phase-based connectivity, which in resting-state EEG stabilize at epoch lengths of about 12 s or longer,^20^ while containing enough data for stable low-frequency spectral estimation. For each window, analysis was performed across five canonical frequency bands: Delta (1 to 4 Hz), Theta (4 to 7 Hz), Alpha (7 to 13 Hz), Beta (13 to 30 Hz), and Gamma (30 to 59 Hz). Three physiological metrics were extracted to characterize both local neurodynamics and network-level interactions: absolute band power (BP), median frequency (MF), and functional connectivity.

Absolute band power was calculated to quantify the amplitude of local neuronal population synchrony via Welch’s method with a 2-second Hamming window and a 50 percent overlap. Median frequency was derived from the power spectral density as the frequency that divides the power within each band into two equal halves, to track shifts of the power distribution within the band, such as the slowing of EEG oscillations. Functional connectivity was measured utilizing the weighted Phase Lag Index (wPLI).^21^ The wPLI method weights phase leads and lags by the magnitude of the imaginary component of the cross-spectrum, rendering the metric insensitive to zero-phase lag interactions. This crucial mathematical property reduces the confounding effects of volume conduction, so that the measured synchronization more likely reflects inter-regional brain communication rather than shared local source activity. For each channel, the wPLI node degree was calculated by summing all its connectivity weights with every other channel in the network. Band power and median frequency are computed from individual channels and wPLI from channel pairs; these metrics can therefore be obtained from as few as one or two electrodes, whereas ES indices require the full scalp network. Node degree was used to summarize the pairwise wPLI values at each channel and thereby reduce the number of features.

To reduce feature dimensionality and prevent overfitting in the predictive modeling phase, these channel-level features (absolute band power, median frequency, and wPLI node degree) were spatially aggregated into six anatomically defined Regions of Interest (ROIs). This was achieved by calculating the arithmetic mean of the features across specific sets of electrodes: Prefrontal (Fp1, Fpz, Fp2, AF7, AF8), Frontal (F7, F3, Fz, F4, F8), Central (FC5, FC6, C3, Cz, C4, CP5, CP6), Temporal (T7, T8), Parietal (P7, P3, Pz, P4, P8), and Occipital (PO7, PO8, O1, Oz, O2). Subsequently, to comprehensively capture both the central tendency and the temporal variability of these neurodynamics over the entire session, the arithmetic mean and the standard deviation (Std) across all 30-second windows were calculated for each ROI and frequency band. This yielded 180 features per session (3 metrics × 5 frequency bands × 6 ROIs × mean and standard deviation).

### Machine learning classification of pre-crisis states

A machine learning pipeline was developed in Python utilizing the scikit-learn library^22^ to test whether the ROI-aggregated EEG features contain multivariable signatures capable of distinguishing the pre-crisis period from distant/post-crisis sessions. To frame a classification problem focused on forecasting a VOC event prior to its clinical onset, the “during crisis” periods were explicitly excluded from the modeling phase, and both distant baselines and post-crisis sessions were combined into the ‘distant/post-crisis’ class.

Three classification algorithms were evaluated to cover a spectrum of decision boundaries: Linear Support Vector Machine (SVM) to detect linearly separable patterns, Random Forest to capture non-linear interactions via ensemble tree learning, and Logistic Regression to provide a probabilistic interpretation of independent predictive contributions. To address the class imbalance, all models weighted each class inversely proportional to its frequency. For the linear SVM and logistic regression, features were standardized using a z-score scaler fitted on the training data within each fold.

To estimate the generalizability of the models to unseen patients and completely prevent data leakage, an outer leave-one-subject-out (LOSO) cross-validation was strictly employed. This design ensures that all sessions belonging to a specific patient were isolated to either the training or the testing set. Within each training fold of the outer loop, optimal hyperparameters were determined via a grid search embedded within an inner 3-fold Stratified Group K-Fold cross-validation. The grid search optimized the regularization parameter (C: 0.01, 0.1, 1, 10) for both the Linear SVM and Logistic Regression models, and tuned the number of estimators (50, 100, 200) alongside the maximum tree depth (2, 3, 4) for the Random Forest classifier.

To mitigate the effect of dimensionality, an automated feature selection step was integrated into the pipeline utilizing the SelectKBest method based on ANOVA F-values. This allowed the models to dynamically select the top informative ROI features (k = 2, 3, or 4) within each training fold. The range of k was kept small because only 20 pre-crisis sessions, the minority class, were available, and too few events per predictor make model estimates unreliable.^23^ Model predictive performance was evaluated using the Area Under the Receiver Operating Characteristic Curve (AUROC) and the F1-score, with 95% confidence intervals for the AUROC computed by participant-clustered nonparametric bootstrap resampling (2,000 iterations) to account for repeated sessions within participants. The statistical significance of each classifier was assessed with a non-parametric permutation test with 1,000 iterations. During this test, session-level class labels were randomly shuffled while maintaining the nested cross-validation structure to generate an empirical null distribution. The analysis was run once with a fixed random seed for the inner cross-validation splits (scikit-learn 1.8.0), and the permutations used the same seed. The p-value was computed as (C + 1)/(N + 1), where C is the number of permutations with an AUROC at least as high as the observed one and N is the number of permutations. Out-of-fold predicted scores were additionally evaluated at the participant level (13 participants with pre-crisis sessions), at the VOC event level (15 events grouped by participant and estimated onset date), and within the 10 participants who contributed both pre-crisis and distant/post-crisis sessions (two-sided paired Wilcoxon signed-rank test).

### Channel-level topographical analysis

To map the longitudinal trajectory of EEG alterations relative to VOCs and explore the spatial topographies across clinical periods, a post-hoc statistical analysis was conducted. This phase evaluated all four clinical periods simultaneously to capture the complete cycle of electrophysiological changes surrounding VOCs. While the machine learning phase relied on spatially averaged ROI data to control dimensionality, this post-hoc analysis utilized the original unaggregated channel-level features. This channel-level approach preserves high-resolution spatial topography, allowing for a data-driven exploration of regional alterations without the anatomical constraints of predefined ROIs. Unlike the classification, which contrasted pre-crisis sessions with all distant/post-crisis sessions, this analysis compared each of the pre-crisis, during-crisis, and post-crisis periods with the distant period. To survey candidate markers broadly across all five canonical frequency bands (delta, theta, alpha, beta, and gamma), the analysis covered all three metrics, each with its mean and standard deviation (15 feature–band combinations; 30 feature maps). Feature–band combinations with at least one significant cluster are presented in the main text and the results of all feature maps in Supplementary Table S2.

A Linear Mixed-Effects (LME) model was fitted independently for each EEG channel using MATLAB and Python. Band power (mean and Std) was log10-transformed before the analysis. The LME framework accommodates the unbalanced longitudinal data structure resulting from the varying number of clinical recordings per patient. The model equation was formulated as y ∼ group + hydroxyurea + genotype + sex + age + (1|subject). The ‘group’ variable designated the four longitudinal periods. Study treatment state was coded at the recording level (No Study Intervention for sessions before the respective study intervention or outside any study regimen; Supplementary Figure S2B) and was not included as a linear fixed effect because recordings spanned different treatment stages across both trials; instead, the same LME analysis was repeated on the 45 recordings classified as No Study Intervention (36 participants; Supplementary Figure S3). A random intercept for subjects (1|subject) was included to control for individual differences in baseline EEG parameters. Hydroxyurea use (yes/no), SCD genotype (HbSS/HbSβ^0^-thalassemia vs. HbSC/HbSβ^+^-thalassemia), sex, and age at enrollment (years, centered) were added as further nuisance regressors because these participant characteristics may influence the EEG features and, as participants contributed different numbers of sessions, their composition differed between the periods.

To control for multiple comparisons across all spatial channels, a channel-level cluster-based permutation test employing a wild bootstrap approach was implemented.^24^ First, the nuisance variance attributable to hydroxyurea use, genotype, sex, age, and subject baseline differences was regressed out utilizing the null LME model to isolate the residuals associated with the VOC periods. Spatial adjacency matrices were defined based on the two-dimensional (top-view) projection of the channel coordinates using Delaunay Triangulation, and initial spatial clusters were formed from the LME residuals using an uncorrected channel-level threshold of alpha = 0.05. The wild bootstrap procedure was then executed by multiplying the true residuals by random signs across subjects. This permutation method was chosen because it preserves the underlying spatial correlation structure of the physiological noise across channels. By applying identical randomized sign allocations across all channels over 10,000 iterations, an empirical null distribution of maximal cluster masses was generated to determine the final statistical significance of the data-driven spatial clusters.

### Ethics

The study was approved by the Indiana University Institutional Review Board (IRB #10056). Written informed consent was obtained from all participants before any study procedure, in a private setting by trained research staff under the oversight of the principal investigator.

### Statistics

Classification performance was summarized by the AUROC, with 95% CIs computed by participant-clustered nonparametric bootstrap resampling (2,000 iterations), and by the F1-score. The significance of each classifier was assessed with the one-sided permutation test described above, without correction across the three classifiers, which addressed the same question. Channel-level clusters were tested with the wild bootstrap described above, which corrects for multiple comparisons across channels. To check that the classification did not reflect the treatment received during the study, self-reported pain, or participant characteristics, we compared the treatment state (No Study Intervention, Active Acupressure, Active Acupuncture, or Sham Acupuncture) and self-reported pain (0–10) at the time of recording between pre-crisis and distant/post-crisis sessions (Fisher’s exact test and Mann–Whitney U test, with sessions treated as independent observations), and compared age, sex, genotype, and hydroxyurea use between participants with and without a pre-crisis session (Table 1). Participant characteristics are reported as median (IQR) or n (%), and the numbers of EEG sessions and VOCs as median (range). Fisher’s exact and Mann–Whitney U tests were two-sided, and p < 0.05 was considered significant. No sample size calculation was done for this analysis; all available recordings of the parent studies were analyzed. Analyses were done in Python 3.11 (scikit-learn 1.8.0 and SciPy) and MATLAB R2024b (EEGLAB).

## Results

### Predictive classification of pre-crisis EEG signatures

The classification analysis included 108 sessions from 35 participants (20 pre-crisis sessions from 13 participants and 88 distant/post-crisis sessions), excluding eight participants who contributed only during-crisis sessions, and the channel-level analysis included 132 sessions from 43 participants (Table 1). Participants had a median age of 29 years (IQR 22–38); 26 (60%) were female, 26 (60%) had HbSS or HbSβ^0^-thalassemia, and 18 (42%) were taking hydroxyurea; a median of one VOC per participant (range 0–6) was reported. Pain levels did not differ significantly between pre-crisis and distant/post-crisis sessions (median 2.7 vs. 1.7 in the 104 sessions with a pain score; Mann–Whitney p = 0.59).

To systematically evaluate the predictive capacity of the extracted ROI features, we compared the classification performance of three machine learning algorithms. Each classifier was trained to distinguish sessions recorded within 30 days before a VOC from distant/post-crisis sessions and was tested on participants not used for training. The Linear SVM and Logistic Regression showed comparable performance, with AUROCs of 0.732 (95% CI 0.608–0.840) and 0.744 (95% CI 0.618–0.857) and F1-scores of 0.43 and 0.44, respectively, whereas the Random Forest performed lower (AUROC 0.641, 95% CI 0.508–0.779; F1-score 0.36) (Figure 2A).

**Figure 2:**
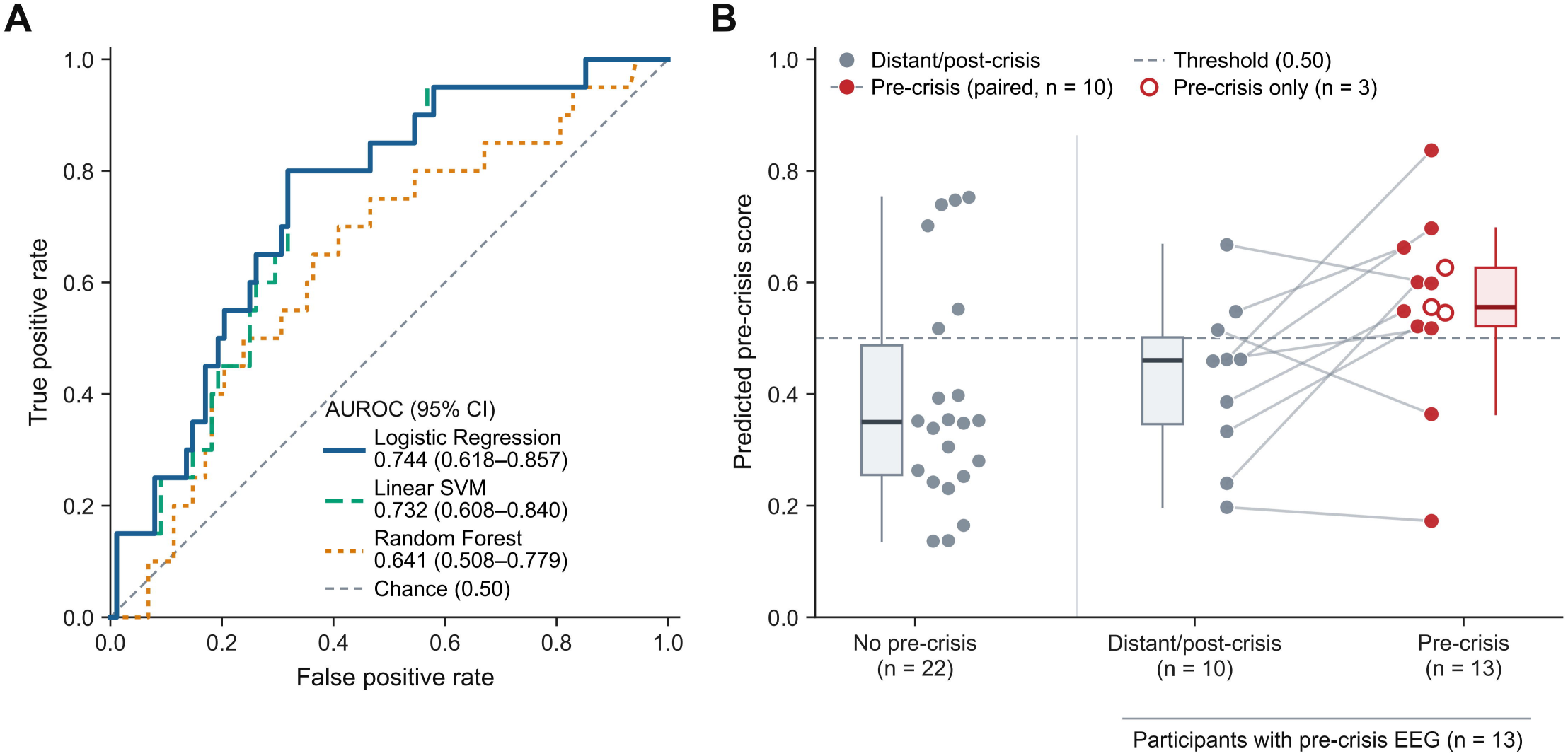
Session-level classification performance and participant-level predicted pre-crisis scores. (A) ROC curve comparison among three distinct classifiers: Logistic Regression (blue solid line), Linear SVM (green dashed line), and Random Forest (orange dotted line) under nested leave-one-subject-out (LOSO) cross-validation (108 sessions from 35 participants). The gray dashed diagonal line indicates chance (0.50); inset values report AUROC (95% participant-clustered bootstrap CI). (B) Participant-level out-of-fold predicted scores for Logistic Regression across all 35 participants: 22 without pre-crisis EEG (gray dots), 10 with paired distant/post-crisis (gray dots) and pre-crisis (red filled dots) means connected by lines, and 3 with pre-crisis sessions only (red open circles). Flanking boxes indicate the median and interquartile range with whiskers extending to 1.5 times the interquartile range; the horizontal dashed line marks the 0.50 threshold.

The statistical significance of each classifier was evaluated via permutation testing. For the Linear SVM, the empirical AUROC score of 0.732 significantly exceeded the null distribution generated by 1,000 session-label permutations. This validation yielded a p-value of 0.008. The corresponding p-values were 0.006 for the Logistic Regression and 0.060 for the Random Forest. The treatment state at the time of recording did not differ significantly between pre-crisis and distant/post-crisis sessions (Fisher’s exact test, p = 0.24; Supplementary Figure S2A), although the 13 sessions recorded under Active Acupressure were all distant/post-crisis sessions. Participants with and without a pre-crisis session did not differ significantly in age, sex, genotype, or hydroxyurea use (p > 0.15, Table 1).

To examine whether session-level performance was driven by a few participants contributing repeated recordings, we summarized Logistic Regression out-of-fold scores at the participant, VOC event, and within-subject levels. At the exploratory 0.50 threshold, at least one pre-crisis session was identified in 11 of 13 participants (84.6%) and before 11 of 15 VOC events with pre-crisis EEG (73.3%), whereas comparison sessions exceeded 0.50 in 26 of 88 sessions (29.5%) and 15 of 32 participants (46.9%). Among the 10 participants with both pre-crisis and distant/post-crisis recordings, 7 of 10 showed higher mean pre-crisis scores across all three classifiers, including all 5 participants with repeated pre-crisis recordings (Logistic Regression median shift +0.139, paired Wilcoxon p = 0.064; Figure 2B and Supplementary Figure S4).

### Channel-level topography across clinical periods

To explore the spatial topographies possibly underlying pre-crisis state classification, we conducted channel-level post-hoc analyses. These cluster-based permutation tests were deployed as an exploratory analysis to characterize scalp-level electrophysiological differences relative to the distant period, complementing the ROI-based classification. To contextualize pre-crisis differences within the broader clinical continuum, we evaluated the contiguous during-crisis and post-crisis periods, thereby delineating the changes of key electrophysiological features across the VOC cycle (Figure 3). Of the 15 feature–band combinations (30 feature maps) tested across all five bands, five formed six significant spatial clusters (p < 0.05), whereas the remaining ten formed none in any comparison (Supplementary Table S2).

**Figure 3:**
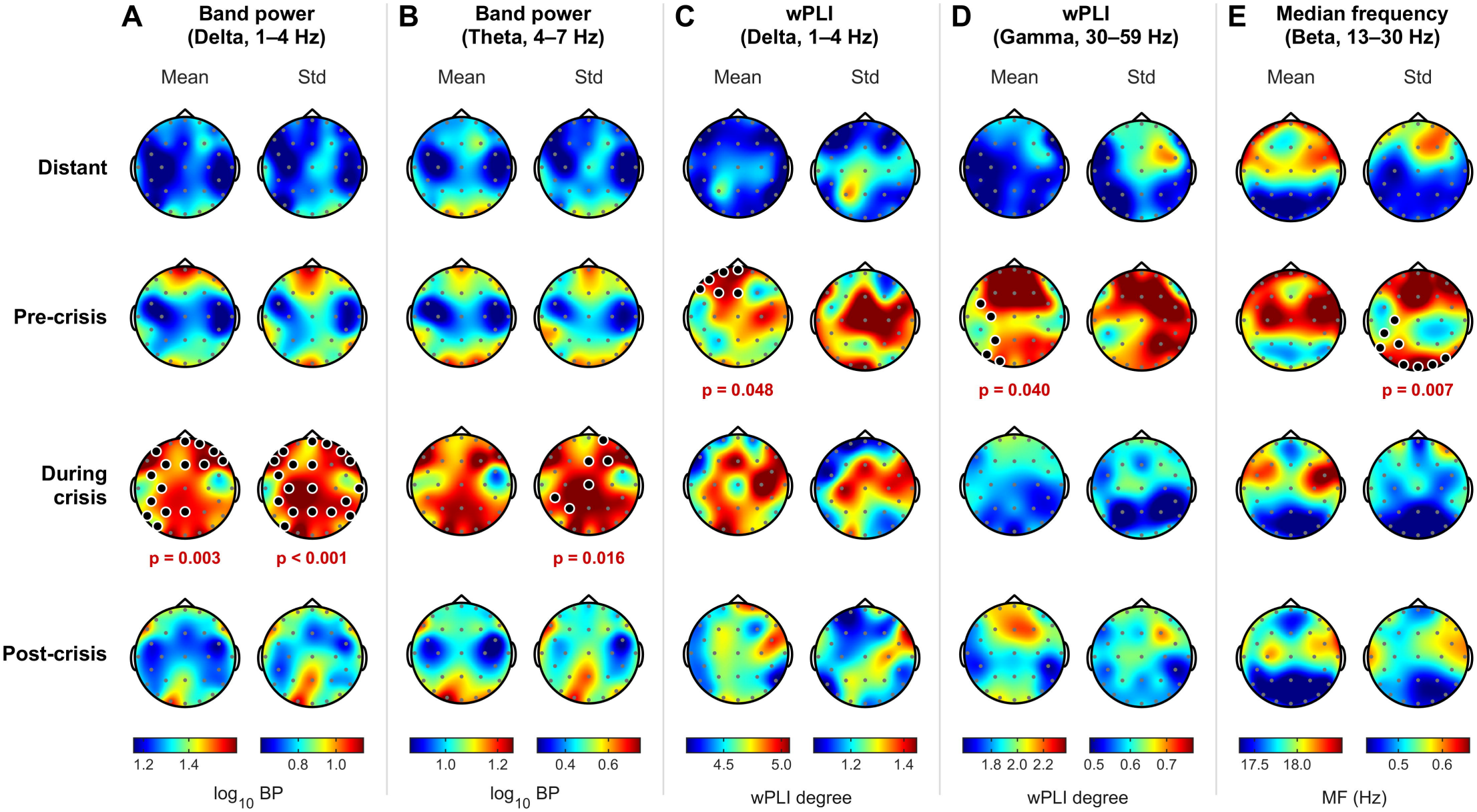
Topographical distribution and cluster-based statistical evaluation of longitudinal EEG alterations across VOC periods. (A to E) Channel-level topographical maps of the five feature–band combinations with at least one significant cluster across all 15 feature–band pairs: BP in the Delta band (A), BP in the Theta band (B), wPLI in the Delta band (C), wPLI in the Gamma band (D), and MF in the Beta band (E). The rows correspond to the four defined clinical periods: Distant, Pre-Crisis, During Crisis, and Post-Crisis. Within each panel, the left and right columns display the Mean and Std components of the respective feature. The color scale below each column indicates the magnitude of the specific physiological metric, mapped across the interpolated 2D scalp surface. Band power is shown on a log10 scale. The maps show the mean of each period after removal of the effects of hydroxyurea use, genotype, sex, age, and participant (132 sessions from 43 participants). The Distant period serves as the statistical reference baseline. Topographical maps corresponding to the VOC-related periods (Pre-Crisis, During Crisis, Post-Crisis) feature specific circular markers (white and black) denoting the exact electrode locations that form statistically significant spatial clusters, as determined by the channel-level cluster-based permutation tests utilizing wild bootstrap. The cluster-level p-values, corrected for multiple comparisons across channels, are provided immediately below their respective maps.

Topographical mapping of Delta BP (Figure 3A) revealed that no pre-crisis cluster reached significance. During the active VOC phase, the mean component showed a widespread 15-channel cluster extending from the prefrontal to the parieto-occipital region (p = 0.003), and the Std component showed a broader 19-channel cluster spanning prefrontal, frontal, central, temporal, and parieto-occipital regions (p < 0.001). Signatures derived from Theta BP (Figure 3B) were characterized by a during-crisis spatial cluster in temporal variability localized to midline/right frontal, central, and left centro-parietal regions (6 channels, p = 0.016). No other significant Theta BP cluster was found for either component in any period.

For Delta wPLI (Figure 3C), pre-crisis differences appeared in an anterior frontal cluster in the mean component (6 channels, p = 0.048), with neither component forming a significant cluster during or after the VOC. Gamma wPLI (Figure 3D) showed a pre-crisis cluster in the mean component over left fronto-central and parieto-occipital regions (5 channels, p = 0.040), with no significant cluster during or after the VOC. Finally, Beta MF (Figure 3E) differed in its temporal variability, exhibiting a significant pre-crisis cluster localized to left centro-parietal and bilateral occipital regions (8 channels, p = 0.007), with no other significant cluster in any period. In the sensitivity analysis restricted to the No Study Intervention subset (45 sessions from 36 participants; Supplementary Figure S3), pre-crisis Delta wPLI mean remained significant (13 channels, p = 0.004, sharing four anterior frontal electrodes: AF7, Fpz, F7, and Fp1), alongside during-crisis Delta BP mean (three clusters, p = 0.025–0.033) and Std (three clusters, p = 0.016–0.027). Pre-crisis Gamma wPLI mean, pre-crisis Beta MF Std, and during-crisis Theta BP Std did not reach significance.

## Discussion

### Multivariable EEG signatures as pre-crisis biomarkers

The primary finding is that impending VOCs in SCD are preceded by a multivariable EEG signature. Using a machine learning framework with automated feature selection, we found that pre-crisis EEG recordings, accompanied by channel-level pre-crisis differences in phase-based connectivity (Delta and Gamma wPLI) and spectral variability (Beta MF), could be discriminated from distant/post-crisis recordings. Pre-crisis and distant/post-crisis recordings did not differ significantly in treatment state or self-reported pain, and participants with and without pre-crisis recordings did not differ significantly in age, sex, genotype, or hydroxyurea use.

These results extend EEG research in SCD from characterizing the chronic disease state to forecasting acute events. Previous resting-state EEG and fMRI studies in SCD compared patients with controls in cross-sectional designs.^5^ With longitudinal recordings across the VOC cycle, the present study suggests that vulnerability to a VOC is, at least in part, a time-varying state that can be measured with EEG, although most of the comparisons underlying the AUROC were between sessions of different patients. Both linear classifiers showed modest discrimination, with 95% confidence intervals for their AUROCs entirely above 0.50. These findings suggest that longitudinal resting EEG, a trackable marker, carries information about the pre-crisis state.

### Delta-band power and connectivity in VOC vulnerability

Compared with distant sessions, pre-crisis sessions showed stronger wPLI-based synchronization of anterior frontal delta activity with other regions, whereas mean delta power and the temporal variability of both delta and theta power were higher during acute VOCs. Cross-sectional studies have reported EEG slowing in SCD, with higher theta power,^7^ higher delta and theta power,^14^ and a lower alpha frequency^10^ than in healthy controls. The present data suggest that frontal delta synchronization increases before a VOC while slow-wave power rises during acute VOCs, although few patients contributed both pre-crisis and distant sessions to confirm this within individuals.

The prefrontal cortex, over which these changes were recorded, exerts top-down control over pain perception and emotional processing,^25–27^ and increased delta activity is a classic sign of reduced cortical function, as after deafferentation of the cortex.^28^ The prefrontal delta synchronization increase is thus compatible with a weakening of top-down pain control, which may contribute to the transition toward increased VOC susceptibility.

Increases in delta synchronization and slow-wave power may arise from cerebral metabolic stress, which in sickle cell anemia is indicated by elevated cerebral oxygen extraction.^29^ Acute hypoxia increased both delta power and delta synchronization in healthy adults,^30^ and in a network model, lowering ATP production likewise reduced neuronal firing and increased its synchronization.^31^ A transient worsening of metabolic stress around a VOC could thus underlie these changes; because cerebral metabolism was not measured here, this hypothesis requires testing, for example with MRI measurements of oxygen extraction before VOCs.

### High-frequency (gamma and beta) dynamics in pain anticipation and processing

In the high-frequency bands, significant pre-crisis clusters appeared in mean Gamma wPLI connectivity over left fronto-central and parieto-occipital electrodes (Figure 3D) and in Beta MF temporal variability (Figure 3E). Although prior studies with continuous pain ratings linked prefrontal gamma amplitude to perceived pain intensity during tonic experimental pain and ongoing chronic pain,^32,33^ the present pre-crisis cluster involved phase synchronization (wPLI) over left fronto-central and parieto-occipital regions rather than prefrontal amplitude; this pattern may reflect pain-related processing, although muscle activity, which overlaps the gamma range, could also contribute.^34^ Because reported pain did not differ significantly before a VOC, such gamma-band changes, if pain-related, would have preceded any change in reported pain.

Beta MF variability, like Gamma wPLI connectivity, formed a significant cluster only before a VOC, over left centro-parietal and bilateral occipital electrodes, and neither formed a significant cluster during or after the VOC. As MF is the frequency that divides band power into two equal halves, greater variability means that the distribution of power within the beta band shifted more between analysis windows. Altered beta activity has been reported in chronic pain, where resting beta power is higher than in healthy participants,^35^ and in SCD, beta-band network organization differs from that of healthy controls.^36^ Whereas these studies compared patients with controls, the present finding relates beta activity to the timing of VOCs, suggesting that it is less stable in the period before a VOC. Because this change was not observed during the VOC, when pain is present, it may reflect a pre-crisis state rather than pain itself, which makes Beta MF variability a promising candidate for anticipating a VOC. Which state it reflects cannot be determined from the present data. Fluctuating resting-state arousal is one possibility, but state anxiety and pain anticipation were not simultaneously recorded, so the behavioral correlates of these high-frequency shifts remain to be established.

### Network criticality and early warning signals in SCD

Taken together, the pre-crisis period showed increased delta and gamma synchronization and greater variability in beta median frequency, two patterns that dynamical systems theory associates with an approaching critical transition. As a system nears such a transition, it recovers more slowly from perturbations, so its fluctuations tend to grow in variance and autocorrelation^37^ and, in spatially extended systems, to become more correlated between neighboring units.^38^ A VOC may represent such a transition, as suggested by our prior work: frequency disassortativity, a network condition that favors explosive synchronization, was stronger during experimental pain in patients with more frequent VOCs and in recordings made within 30 days of a VOC, and in a network model it increased the network’s responsiveness to perturbation.^10^

In this framework, the increases in anterior frontal Delta wPLI and left fronto-parieto-occipital Gamma wPLI resemble rising correlation between units, and the greater variability of Beta MF over left centro-parietal and bilateral occipital electrodes resembles rising variance. This variability increase occurred at electrodes where mean Beta MF did not change significantly, so it is unlikely to be a mere by-product of higher mean levels. Because these changes appeared across several bands in the same period, a single system-level account may explain them more economically than separate band-specific mechanisms.

This resemblance remains indirect. We compared clinical periods rather than following patients as a VOC approached, did not compute autocorrelation, and could not test whether the low- and high-frequency changes occurred in the same individuals. These gaps lead to testable predictions: with denser recordings before VOCs, variance and autocorrelation should rise progressively as a VOC approaches, and the low- and high-frequency changes should co-occur within patients. If these predictions hold, they would support the view that the brain network operates closer to a critical transition before a VOC, so that small peripheral or central perturbations could trigger the abrupt, large-scale shift in cortical state that we hypothesize accompanies a VOC.

### Predictive machine learning framework in brain networks

Forecasting episodic clinical events from brain signals has been pursued in epilepsy, where intracranial EEG has enabled prospective seizure prediction in a small clinical trial,^39,40^ and in migraine, where daily imaging of a patient over 30 days showed hypothalamic activity changing in the 24 hours before attack onset.^41^ Resting-state EEG may likewise capture an approaching VOC, because neural activity is tightly coupled to cerebral blood flow and metabolism,^42^ which are altered in SCD, as discussed above.

Previous predictive models in SCD have used wearable physiological signals, such as heart rate and step count, to estimate pain scores during and after an acute VOC,^43,44^ while nocturnal peripheral vasoconstriction measured by finger photoplethysmography has been shown to predict long-term VOC frequency in children with SCD.^45^ The present framework instead uses repeated recordings of brain activity to identify the period before a VOC, and the channel-level differences in pre-crisis sessions, including anterior frontal Delta wPLI, left fronto-parieto-occipital Gamma wPLI, and Beta MF variability, can be interpreted physiologically, as discussed above. This interpretability follows from the design of the pipeline. With few pre-crisis sessions, complex models such as deep neural networks are prone to overfitting and difficult to interpret; the present pipeline instead aggregated channel-level features into six ROIs, summarized each by its mean and temporal variability, and selected a small number of features within nested, subject-wise cross-validation. Each candidate feature represents a specific electrophysiological measure within a defined frequency band and scalp region, facilitating physiological interpretation.

### Clinical implications for preemptive pain monitoring

Because VOC management is currently largely reactive, a signal that precedes the VOC could allow earlier intervention. Prior wearable and peripheral physiological studies have primarily estimated pain once a VOC is under way or predicted long-term VOC frequency, rather than imminent onset. The present EEG approach instead targets changes in brain activity in the 30 days before the clinical onset of a VOC. If validated prospectively, such a signal could give clinicians time to adjust disease-modifying therapies, introduce targeted neuromodulation, or optimize preemptive analgesia. The current classifier provides a proof-of-concept for non-invasive, EEG-based risk stratification in SCD.

### Limitations

Several limitations of this study should be acknowledged. First, the sample was modest and retrospective, with uneven recording frequency across 20 pre-crisis sessions from 13 participants (15 observed VOC events). Consequently, participant- and event-level detection summaries apply only to VOCs preceded by recorded EEG rather than all clinical VOCs, most comparison sessions in dual-class participants (22 of 26) were post-crisis, and the present data do not establish that repeated recordings improve individual predictive performance; replication in larger, multicenter prospective longitudinal cohorts with more frequent EEG sampling is required to establish the robustness and generalizability of these findings. Second, the AUROC indicates that these EEG features alone are not yet sufficient for a clinically actionable forecasting tool; future work should test whether additional physiological variables or personalized baselines improve accuracy. Third, VOCs differed in duration, and the small number of pre-crisis sessions did not allow these differences to be modeled.

Fourth, apart from adjusting the channel-level comparisons for hydroxyurea use, genotype, sex, and age, this study did not systematically control for potential clinical confounders, including standard-of-care (SoC) medications (e.g., analgesics), arousal, sleep quality, and comorbidities. In addition, because recordings spanned different treatment stages across the parent acupuncture and acupressure trials, study interventions were not entered as linear fixed effects in the channel-level models, and the analyses were instead repeated in the 45-session sensitivity subset (Supplementary Figure S3), where pre-crisis Gamma wPLI and Beta MF clusters did not reach significance; thus, residual treatment effects on those markers cannot be excluded. In SCD, withholding or manipulating SoC therapies is ethically and clinically prohibitive because it risks precipitating VOCs. Evaluating the EEG markers during ongoing SoC therapy therefore tests them under representative clinical conditions, at the cost of experimental control. Future longitudinal studies should incorporate SoC parameters as model covariates.

Fifth, the channel-level cluster tests were corrected for multiple comparisons across channels but not across the 30 feature maps and three period comparisons (Supplementary Table S2), and the sensitivity subset contained only six pre-crisis sessions nested within the full dataset rather than an independent replication (Supplementary Figure S3); the channel-level clusters should therefore be regarded as exploratory.

### Conclusion

This study suggests that VOCs in SCD are preceded by multivariable alterations in resting-state EEG, defining a quantifiable pre-crisis neural signature. Changes in low- and high-frequency connectivity (Delta and Gamma wPLI) and beta-band variability (Beta MF) may serve as candidate biomarkers of heightened VOC vulnerability. Within a network criticality framework, this multivariable pattern is consistent with an early warning signal, while recognizing that direct mechanistic evidence remains to be formally established. Overall, the findings provide a foundational proof-of-concept for EEG-based pre-crisis risk stratification and motivate larger, longitudinal studies to refine, personalize, and prospectively validate such neurophysiological markers for preemptive clinical interventions.

## Data Availability

The analysis code is publicly available at https://github.com/pangyuj/scd-eeg-voc-prediction. The data that support the findings of this study are available from the corresponding authors upon reasonable request.

## Contributors

P.J.: conceptualization, methodology, software, formal analysis, data curation, visualization, writing – original draft, and writing – review & editing. U.L.: conceptualization, supervision, and writing – review & editing. A.Q.P.: investigation, data curation, project administration, and writing – review & editing. S.E.H.: conceptualization and writing – review & editing. Z.L.: methodology and writing – review & editing. R.E.H.: conceptualization and writing – review & editing. Y.W.: conceptualization, investigation, resources, funding acquisition, project administration, and writing – review & editing. P.J., A.Q.P., and Y.W. accessed and verified the underlying data. All authors had full access to all the data in the study and accepted responsibility to submit for publication.

## Declaration of generative AI and AI-assisted technologies in the manuscript preparation process

During the preparation of this work, the authors used Claude (Anthropic) for language editing, translation, and grammar support, for literature discovery and summarization, and for code generation and debugging. After using this tool, the authors reviewed and edited the content as needed and take full responsibility for the content of the publication.

## Acknowledgments

This work was supported by the National Institutes of Health (grant 5R00AT010012) and Indiana University Health–Indiana University School of Medicine Strategic Research Initiative funding to Y.W. The authors thank the Indiana Clinical and Translational Sciences Institute (CTSI) and the Stark Neurosciences Research Institute for providing support.

## References

1 Piel FB, Steinberg MH, Rees DC. Sickle cell disease. N Engl J Med 2017; 376: 1561–73.

2 Darbari DS, Sheehan VA, Ballas SK. The vaso-occlusive pain crisis in sickle cell disease: definition, pathophysiology, and management. Eur J Haematol 2020; 105: 237–46.

3 Campbell CM, Moscou-Jackson G, Carroll CP, Kiley K, Haywood C, Lanzkron S, et al. An evaluation of central sensitization in patients with sickle cell disease. J Pain 2016; 17: 617–27.

4 Fitzcharles M-A, Cohen SP, Clauw DJ, Littlejohn G, Usui C, Häuser W. Nociplastic pain: towards an understanding of prevalent pain conditions. Lancet 2021; 397: 2098–110.

5 Case M, Zhang H, Mundahl J, Datta Y, Nelson S, Gupta K, et al. Characterization of functional brain activity and connectivity using EEG and fMRI in patients with sickle cell disease. Neuroimage Clin 2017; 14: 1–17.

6 Darbari DS, Hampson JP, Ichesco E, Kadom N, Vezina G, Evangelou I, et al. Frequency of hospitalizations for pain and association with altered brain network connectivity in sickle cell disease. J Pain 2015; 16: 1077–86.

7 Case M, Shirinpour S, Zhang H, Datta YH, Nelson SC, Sadak KT, et al. Increased theta band EEG power in sickle cell disease patients. J Pain Res 2018; 11: 67–76.

8 Wang Y, Hardy SJ, Ichesco E, Zhang P, Harris RE, Darbari DS. Alteration of grey matter volume is associated with pain and quality of life in children with sickle cell disease. Transl Res 2022; 240: 17–25.

9 Lee U, Kim H, Kim M, Oh G, Joo P, Park A, et al. Proximity to explosive synchronization determines network collapse and recovery trajectories in neural and economic crises. Proc Natl Acad Sci USA 2025; 122: e2505434122.

10 Joo P, Kim M, Kish B, Nair VV, Tong Y, Liu Z, et al. Brain network hypersensitivity underlies pain crises in sickle cell disease. Sci Rep 2024; 14: 7315.

11 Olde Rikkert MGM, Dakos V, Buchman TG, de Boer R, Glass L, Cramer AOJ, et al. Slowing down of recovery as generic risk marker for acute severity transitions in chronic diseases. Crit Care Med 2016; 44: 601–6.

12 Lee U, Kim M, Lee K, Kaplan CM, Clauw DJ, Kim S, et al. Functional brain network mechanism of hypersensitivity in chronic pain. Sci Rep 2018; 8: 243.

13 Kim M, Harris RE, DaSilva AF, Lee U. Explosive synchronization-based brain modulation reduces hypersensitivity in the brain network: a computational model study. Front Comput Neurosci 2022; 16: 815099.

14 Lopes TS, Santana JE, Silva WS, Fraga FJ, Montoya P, Sá KN, et al. Increased delta and theta power density in sickle cell disease individuals with chronic pain secondary to hip osteonecrosis: a resting-state EEG study. Brain Topogr 2024; 37: 859–73.

15 Ballas SK. More definitions in sickle cell disease: steady state v base line data. Am J Hematol 2012; 87: 338.

16 Delorme A, Makeig S. EEGLAB: an open source toolbox for analysis of single-trial EEG dynamics including independent component analysis. J Neurosci Methods 2004; 134: 9–21.

17 Perrin F, Pernier J, Bertrand O, Echallier JF. Spherical splines for scalp potential and current density mapping. Electroencephalogr Clin Neurophysiol 1989; 72: 184–7.

18 Bell AJ, Sejnowski TJ. An information-maximization approach to blind separation and blind deconvolution. Neural Comput 1995; 7: 1129–59.

19 Pion-Tonachini L, Kreutz-Delgado K, Makeig S. ICLabel: an automated electroencephalographic independent component classifier, dataset, and website. Neuroimage 2019; 198: 181–97.

20 Fraschini M, Demuru M, Crobe A, Marrosu F, Stam CJ, Hillebrand A. The effect of epoch length on estimated EEG functional connectivity and brain network organisation. J Neural Eng 2016; 13: 036015.

21 Vinck M, Oostenveld R, van Wingerden M, Battaglia F, Pennartz CMA. An improved index of phase-synchronization for electrophysiological data in the presence of volume-conduction, noise and sample-size bias. Neuroimage 2011; 55: 1548–65.

22 Pedregosa F, Varoquaux G, Gramfort A, Michel V, Thirion B, Grisel O, et al. Scikit-learn: machine learning in Python. J Mach Learn Res 2011; 12: 2825–30.

23 Peduzzi P, Concato J, Kemper E, Holford TR, Feinstein AR. A simulation study of the number of events per variable in logistic regression analysis. J Clin Epidemiol 1996; 49: 1373–9.

24 Maris E, Oostenveld R. Nonparametric statistical testing of EEG- and MEG-data. J Neurosci Methods 2007; 164: 177–90.

25 Ong W-Y, Stohler CS, Herr DR. Role of the prefrontal cortex in pain processing. Mol Neurobiol 2019; 56: 1137–66.

26 Seminowicz DA, Moayedi M. The dorsolateral prefrontal cortex in acute and chronic pain. J Pain 2017; 18: 1027–35.

27 Urien L, Wang J. Top-down cortical control of acute and chronic pain. Psychosom Med 2019; 81: 851–8.

28 Gloor P, Ball G, Schaul N. Brain lesions that produce delta waves in the EEG. Neurology 1977; 27: 326–33.

29 Fields ME, Guilliams KP, Ragan D, Binkley MM, Mirro A, Fellah S, et al. Hydroxyurea reduces cerebral metabolic stress in patients with sickle cell anemia. Blood 2019; 133: 2436–44.

30 Coronel-Oliveros C, Medel V, Whitaker GA, Astudillo A, Gallagher D, Z-Rivera L, et al. Elevating understanding: linking high-altitude hypoxia to brain aging through EEG functional connectivity and spectral analyses. Netw Neurosci 2024; 8: 275–92.

31 Joo P, Lee H, Wang S, Kim S, Hudetz AG. Network model with reduced metabolic rate predicts spatial synchrony of neuronal activity. Front Comput Neurosci 2021; 15: 738362.

32 Schulz E, May ES, Postorino M, Tiemann L, Nickel MM, Witkovsky V, et al. Prefrontal gamma oscillations encode tonic pain in humans. Cereb Cortex 2015; 25: 4407–14.

33 May ES, Nickel MM, Ta Dinh S, Tiemann L, Heitmann H, Voth I, et al. Prefrontal gamma oscillations reflect ongoing pain intensity in chronic back pain patients. Hum Brain Mapp 2019; 40: 293–305.

34 Muthukumaraswamy SD. High-frequency brain activity and muscle artifacts in MEG/EEG: a review and recommendations. Front Hum Neurosci 2013; 7: 138.

35 Zebhauser PT, Hohn VD, Ploner M. Resting-state electroencephalography and magnetoencephalography as biomarkers of chronic pain: a systematic review. Pain 2023; 164: 1200–21.

36 Case M, Shirinpour S, Vijayakumar V, Zhang H, Datta Y, Nelson S, et al. Graph theory analysis reveals how sickle cell disease impacts neural networks of patients with more severe disease. Neuroimage Clin 2019; 21: 101599.

37 Scheffer M, Bascompte J, Brock WA, Brovkin V, Carpenter SR, Dakos V, et al. Early-warning signals for critical transitions. Nature 2009; 461: 53–9.

38 Dakos V, van Nes EH, Donangelo R, Fort H, Scheffer M. Spatial correlation as leading indicator of catastrophic shifts. Theor Ecol 2010; 3: 163–74.

39 Kuhlmann L, Lehnertz K, Richardson MP, Schelter B, Zaveri HP. Seizure prediction — ready for a new era. Nat Rev Neurol 2018; 14: 618–30.

40 Cook MJ, O’Brien TJ, Berkovic SF, Murphy M, Morokoff A, Fabinyi G, et al. Prediction of seizure likelihood with a long-term, implanted seizure advisory system in patients with drug-resistant epilepsy: a first-in-man study. Lancet Neurol 2013; 12: 563–71.

41 Schulte LH, May A. The migraine generator revisited: continuous scanning of the migraine cycle over 30 days and three spontaneous attacks. Brain 2016; 139: 1987–93.

42 Iadecola C. The neurovascular unit coming of age: a journey through neurovascular coupling in health and disease. Neuron 2017; 96: 17–42.

43 Johnson A, Yang F, Gollarahalli S, Banerjee T, Abrams D, Jonassaint J, et al. Use of mobile health apps and wearable technology to assess changes and predict pain during treatment of acute pain in sickle cell disease: feasibility study. JMIR Mhealth Uhealth 2019; 7: e13671.

44 Vuong C, Utkarsh K, Stojancic R, Subramaniam A, Fernandez O, Banerjee T, et al. Use of consumer wearables to monitor and predict pain in patients with sickle cell disease. Front Digit Health 2023; 5: 1285207.

45 Chalacheva P, Ji Y, Rosen CL, DeBaun MR, Khoo MCK, Coates TD. Nocturnal peripheral vasoconstriction predicts the frequency of severe acute pain episodes in children with sickle cell disease. Am J Hematol 2021; 96: 60–8.

