## Supplementary material for "Identification of a Cerebral Neurophysiological Signature Preceding Vaso-Occlusive Crises in Sickle Cell Disease"

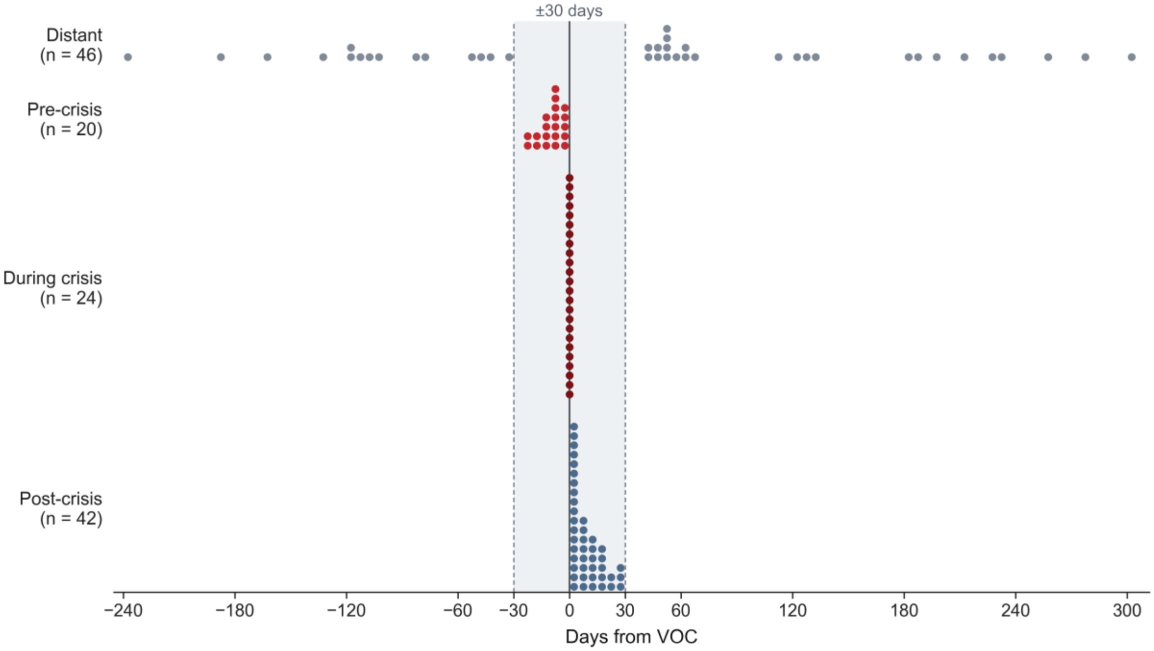

**Supplementary Figure S1: Timing of EEG sessions relative to vaso-occlusive crises (VOCs).** Each dot is one session, placed by its distance from the VOC used to assign its clinical period (negative, before the VOC; positive, after the VOC; 5-day bins) and grouped by clinical period. Shading marks the 30-day windows before and after a VOC. Six distant sessions are not shown (five from three participants with no recorded VOC and one >1 year after a VOC).

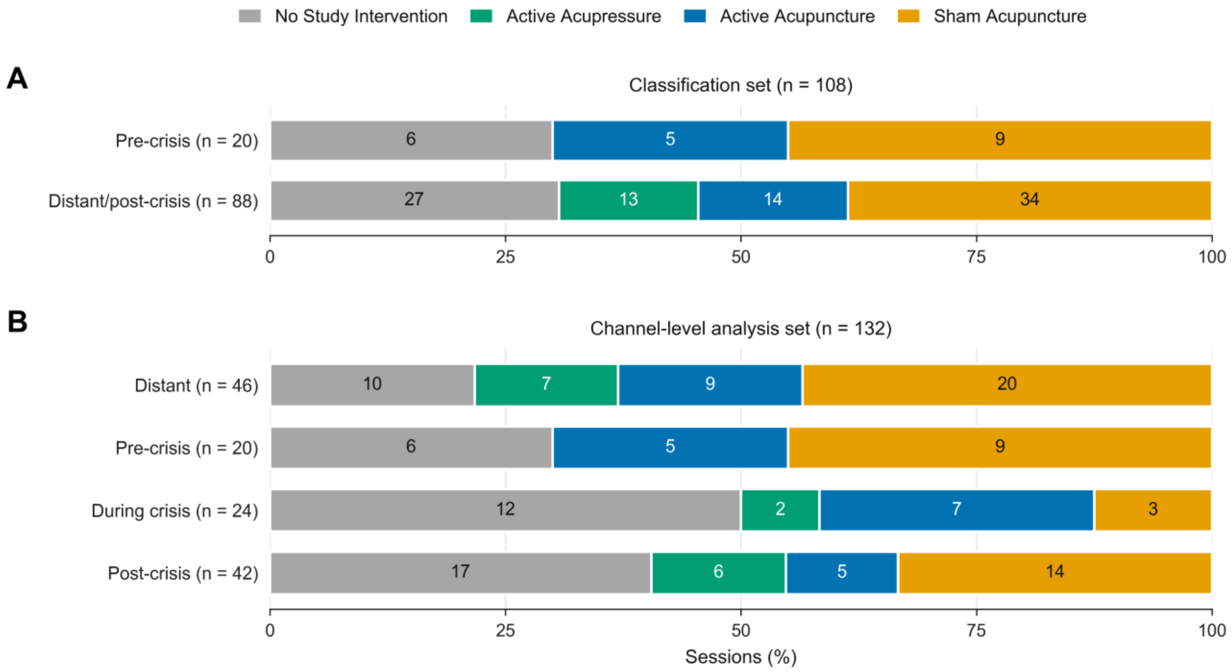

**Supplementary Figure S2: Treatment state at the time of recording by clinical period.** (A) Classification set (108 sessions): pre-crisis and distant/post-crisis sessions (Fisher’s exact test, $p = 0.24$). (B) Channel-level analysis set (132 sessions): the four clinical periods (Fisher’s exact test, $p = 0.051$). Bars show the percentage of sessions in each treatment state; numbers in the bars are session counts. Sessions were treated as independent observations in the tests. Treatment states at the time of recording are categorized as: sessions before the respective study intervention or outside any study regimen as No Study Intervention, acupressure during and after the program as Active Acupressure, and acupuncture during and after treatment as Active or Sham Acupuncture.

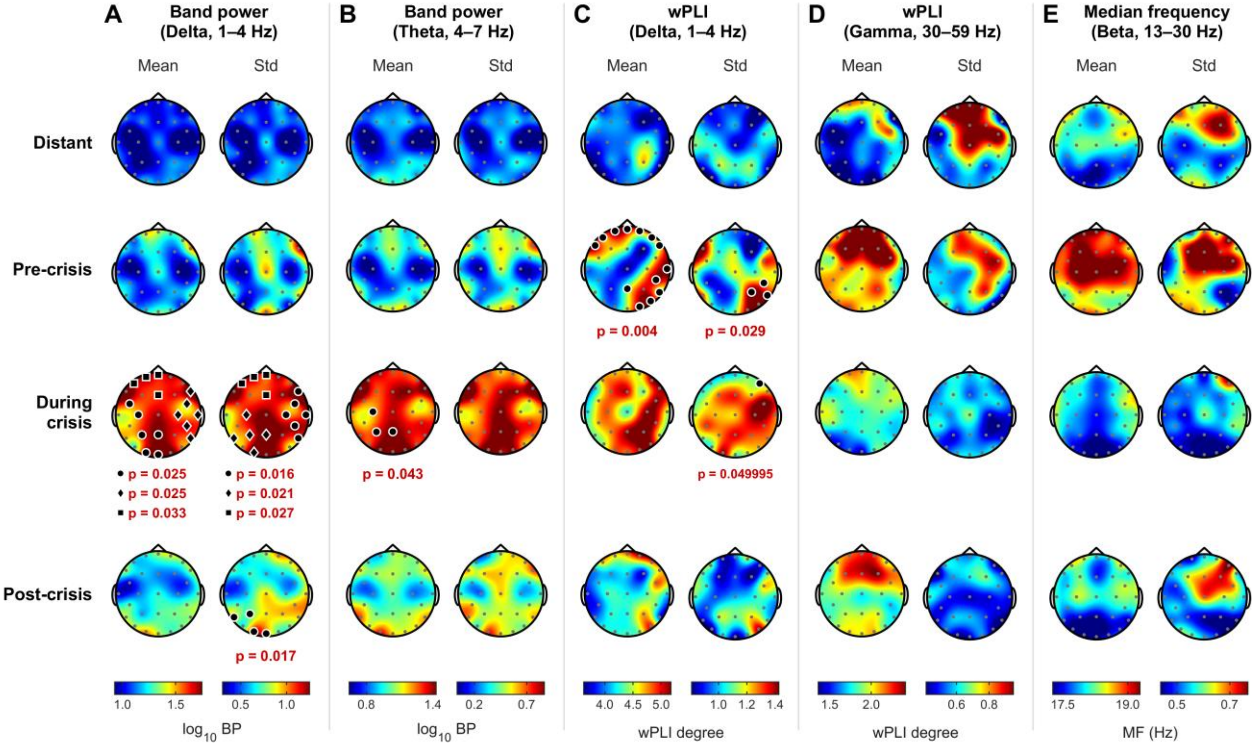

**Supplementary Figure S3: Sensitivity analysis of channel-level topographies across clinical periods in the No Study Intervention subset (45 sessions from 36 participants; Distant $n = 10$, Pre-crisis $n = 6$, During crisis $n = 12$, Post-crisis $n = 17$). Panels A to E match Figure 3 (BP Delta, BP Theta, wPLI Delta, wPLI Gamma, and MF Beta), adjusted for the same participant covariates (hydroxyurea use, genotype, sex, and age, with participant random intercepts). Markers denote electrodes forming significant spatial clusters ($p < 0.05$) relative to the Distant period, with cluster p-values below each map; different marker shapes within a map indicate separate clusters.**

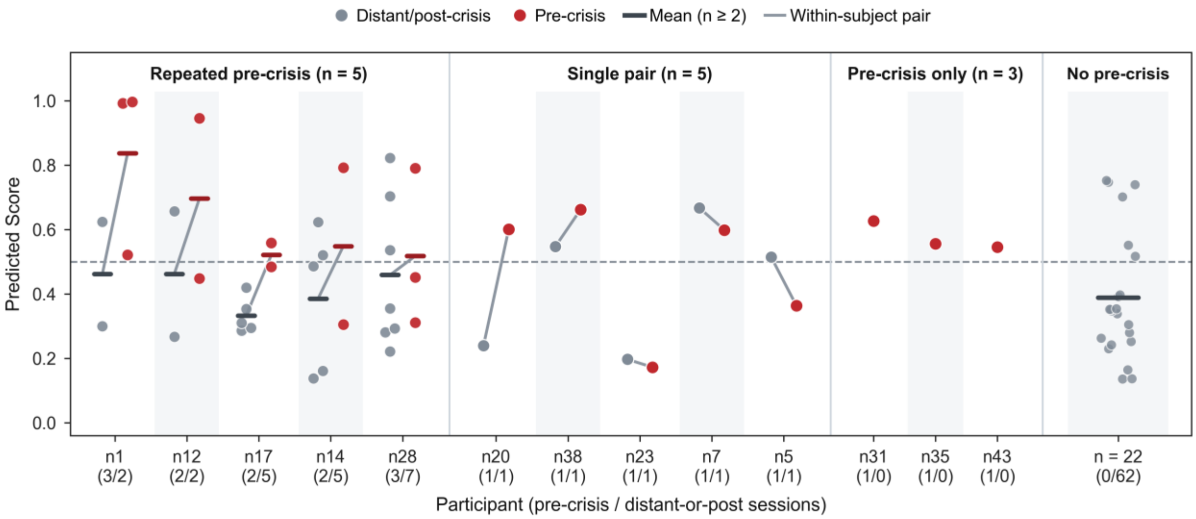

Supplementary Figure S4: Individual session-level and participant-level out-of-fold predicted pre-crisis scores (Logistic Regression, 108 sessions across 35 participants). Participants with pre-crisis recordings (n = 13) are grouped into repeated pre-crisis with distant/post-crisis recordings (n = 5), single pair (n = 5), and pre-crisis only (n = 3); the remaining 22 participants contributed only distant/post-crisis recordings (62 sessions, shown as participant means on the right). Gray and red dots denote distant/post-crisis and pre-crisis sessions; horizontal bars mark within-participant means ($n \geq 2$) and the group mean on the right, gray lines connect paired means, numbers in parentheses under each ID give (pre-crisis / distant-or-post) session counts, and the dashed line marks the 0.50 threshold.

### Supplementary Table S1: Study eligibility criteria.

| |
|---|
| **Inclusion criteria** |
| • Any gender |
| • Aged 14–80 years (NCT05045820) or 18–80 years (NCT06511453) |
| • Right-handed |
| • Have been diagnosed with SCD (includes but not limited to SS, SC or other type) and experiencing chronic pain in the past 6 months or vaso-occlusive crisis (VOC) in the past 12 months. |
| • Subjects with an ongoing VOC (or hospitalization) during enrollment will not be scheduled for quantitative sensory testing (QST) and MRI sessions; other scheduled sessions will remain (NCT05045820). |
| • Willing to limit current medications or treatment modalities for control of pain symptoms, and the introduction of any new ones, during the study visits. |
| • Able to travel to the study site to participate in scheduled visits (questionnaires, QST, EEG and MRI) and receive acupuncture treatments up to two times weekly for 5 weeks as scheduled (NCT05045820), or adhere to self-administered acupressure every other day for 5 weeks (NCT06511453). |
| • Fluent in English and capable of giving written informed consent. |
| **Exclusion criteria** |
| • Subjects with COVID-19 suspicion or confirmation |
| • Recent/ongoing alternative pain management with acupuncture, acupressure, or acupuncture-related techniques within the last 6 months. |
| • Presence of a known coagulation abnormality: Thrombocytopenia (mild thrombocytopenia with a platelet range of 51,000–100,000/µL will be further evaluated for inclusion consideration), or bleeding diathesis that may preclude the safe use of acupuncture (NCT05045820). |
| • Presence of a concurrent autoimmune or inflammatory disease such as rheumatoid arthritis, systemic lupus erythematosus, inflammatory bowel disease, etc. that causes pain or any other chronic pain condition with pain greater than sickle pain. |
| • Recent (30 days) initiation or dose adjustment of stimulant medications, such as those used to treat ADD/ADHD (e.g., amphetamine/dextroamphetamine [Adderall®], methylphenidate, dextroamphetamine), or the fatigue associated with sleep apnea or shift work (e.g., modafinil). |
| • Disease/Condition History: Head injury with substantial loss of consciousness, peripheral neuropathy of known cause that interferes with activities of daily living, known non-SCD related severe psychiatric illnesses (e.g., current schizophrenia, major depression with suicidal ideation), and/or significant visual, motor, or auditory impairment that would interfere with the ability to perform study visit-related activities. |
| • Subjects with contraindications to MRI scans, including but not limited to surgical clips, surgical staples, metal implants, cardiac rhythmic disorders, seizure disorders, and certain metallic dental material, will not be scheduled for MRI visits (NCT05045820). |
| • Exclusion for partial QST or MRI scan session: Subjects with a history of vascular surgery in the lower limbs or current lower limb vascular dysfunction will not receive conditioned pressure pain stimuli in the lower limb (NCT05045820). |
| • Subjects with Worker’s Compensation, Workman’s Compensation, civil litigation or disability claims pertinent to the subject’s sickle cell disease; current involvement in out-of-court settlements for claims pertinent to the subject’s sickle cell disease; or currently receiving monetary compensation as a result of any of the above. |
| • Participation in other studies: Concurrent participation in other therapeutic trials with overlapping research purposes. |
| • Pregnant or nursing. |

**Supplementary Table S2: Channel-level cluster-based permutation tests of the clinical periods for all feature maps (30 feature maps; 132 sessions from 43 participants; same model as Figure 3).** Each cell gives the cluster-level p-value of the cluster with the lowest p-value in that comparison, followed in parentheses by the number of channels in the cluster (e.g., 0.048 (6): $p = 0.048$, six channels); – indicates that no channel reached the channel-level threshold ($p < 0.05$), so that no cluster was formed. All clusters with $p < 0.05$ showed higher values than in the distant period.

| Feature | Pre-crisis vs. distant<br>p (channels) | During crisis vs. distant<br>p (channels) | Post-crisis vs. distant<br>p (channels) |
| --- | --- | --- | --- |
| Delta BP, mean | 0.175 (1) | 0.003 (15) | 0.184 (1) |
| Delta BP, Std | 0.087 (2) | <0.001 (19) | 0.157 (1) |
| Theta BP, mean | – | 0.076 (1) | – |
| Theta BP, Std | 0.409 (1) | 0.016 (6) | 0.161 (1) |
| Alpha BP, mean | – | – | – |
| Alpha BP, Std | – | – | – |
| Beta BP, mean | – | – | – |
| Beta BP, Std | 0.081 (3) | 0.285 (1) | 0.297 (1) |
| Gamma BP, mean | – | – | 0.146 (1) |
| Gamma BP, Std | 0.172 (1) | 0.358 (1) | 0.219 (1) |
| Delta wPLI, mean | 0.048 (6) | – | – |
| Delta wPLI, Std | 0.106 (3) | – | – |
| Theta wPLI, mean | – | 0.233 (1) | – |
| Theta wPLI, Std | – | – | – |
| Alpha wPLI, mean | – | – | – |
| Alpha wPLI, Std | – | – | 0.239 (1) |
| Beta wPLI, mean | 0.532 (1) | – | 0.193 (1) |
| Beta wPLI, Std | – | – | – |
| Gamma wPLI, mean | 0.040 (5) | – | – |
| Gamma wPLI, Std | 0.177 (1) | – | – |
| Delta MF, mean | 0.293 (1) | 0.328 (1) | 0.368 (1) |
| Delta MF, Std | – | – | – |
| Theta MF, mean | – | 0.137 (1) | – |
| Theta MF, Std | – | 0.193 (1) | 0.105 (2) |
| Alpha MF, mean | – | – | – |
| Alpha MF, Std | 0.386 (1) | – | – |
| Beta MF, mean | – | – | – |
| Beta MF, Std | 0.007 (8) | – | 0.396 (1) |
| Gamma MF, mean | – | – | – |
| Gamma MF, Std | 0.0502 (1) | – | – |
